# Artificial intelligence-assisted pharmacoepidemiology in pregnancy: a privacy-preserving workflow for bias control in a national primary-care database

**DOI:** 10.64898/2026.12.01.26369407

**Authors:** Alfredo Vannacci, Giada Crescioli, Costanza Cacini, Claudia Ravaldi, Elena Zanzottera Ferrari, Pasquale Palladino, Roberto Bonaiuti

## Abstract

**Purpose:** Studies of medicines in pregnancy on routine data must control biases (immortal time bias, confounding by indication and others), keep protected data within the licensed environment and program every analysis. Within the ADVANCE project, we describe a workflow in which investigators formulate clinical questions and analysis plans, an AI coding agent writes and refines locally executed code, and correctness is tested by implementation in two languages.

**Methods:** An extract of THIN Italy was restricted to women aged 15–44 years at extraction with pregnancy-related records and to 19 Anatomical Therapeutic Chemical (ATC) classes chosen in advance. Each line went from clinical question and literature framing to an analysis plan within a common episode-level design (early-pregnancy exposure window, composite outcome of pregnancy loss or preterm birth, cluster-robust errors), implementation in Python and Stata, parity check and interpretation against expectation.

**Results:** Of 19,332 episodes, 13,809 in 11,998 women were analysable and 1,678 (12.2%) ended in spontaneous abortion, unspecified loss or preterm birth. Five successive versions of the common design, each applied to all lines, corrected eleven defects; better case ascertainment raised the analysable population from 4,294 women to 13,809 episodes and lowered recorded spontaneous abortion from 26.9% to 11.2%. An audit against 100 methodological papers found 22 pitfalls, none unaddressed. Fourteen lines reached parity under the final design; three questions were downgraded where data were insufficient.

**Conclusions:** Leaving questions and design to investigators and confining an AI agent to implementation verified by parity allowed a bias-controlled design to be refined and applied to every answerable question.

**Key Points:**

- Within the ADVANCE project, investigators formulated the clinical questions and analysis plans, and an AI coding agent wrote and refined the code, run locally on a national primary-care pregnancy cohort.
- Five successive versions of a common design corrected selection, immortal time and exposure-dating biases; recorded spontaneous abortion fell from 26.9% of women to 11.2% of episodes.
- Fourteen research lines, covering every question that the extracted data could support, were analysed under one design.
- The same code can be carried to other databases by remapping their variables.
- Python and Stata implementations agreed on every line, and all analyses can be re-run without any AI system.

**Plain Language Summary:** Medicines and vaccines are often needed during pregnancy, and their safety is studied mostly on routine health records, which a data provider keeps in a protected environment and makes available for a limited period. Such analyses can be distorted by bias, for instance when the women compared were observed for different times or differ in the illness treated, and writing and checking the code for each analysis takes so long that only a few questions are usually studied. Here we propose a different approach, based on recent artificial-intelligence agents, and apply it to the records of Italian general practitioners in the ADVANCE project. The researchers set every clinical question and analysis plan, and the agent wrote the code, which ran only on the researchers’ computer; each analysis was written in two programming languages and accepted only when the two versions agreed. We improved the design in five successive versions, each removing the biases found before, and applied it to fourteen questions. Anyone with the same data can repeat the analyses without artificial intelligence. What the approach can show depends on how many and which data the database holds, and the method can serve other data sources and clinical areas.

## 1 Introduction

Studies of medicines based on routinely collected health data inform regulatory and clinical decisions, and reporting standards and structured templates exist to make their implementation transparent (Benchimol et al. 2015; Langan et al. 2018; Wang et al. 2021). Reproduction of 150 published database studies by independent investigators found close agreement for most results, with divergences largely explained by incomplete reporting of implementation choices (Wang et al. 2022a; Wang et al. 2016). When nine teams rebuilt one cohort from its published description, their cohorts ranged from a third to ten times the original size (Ostropolets et al. 2023), and programming code was shared by 4.8% of the articles published in *Pharmacoepidemiology and Drug Safety* between 2017 and 2022 (Tazare et al. 2024). Conventionally, each analysis takes weeks of specification, programming and checking, so investigators usually select two or three questions at the outset and do not learn which others the dataset could have supported.

The estimated association between an exposure and an outcome can change direction across thousands of alternative model specifications (Patel et al. 2015), choices in inclusion criteria, cohort definition and data processing add comparable variability (Klau et al. 2021; Palpacuer et al. 2019), and design and analysis parameters, chiefly outcome algorithms and the definition of follow-up, explained a third of the variation among database studies of the same drug comparison (Wang et al. 2022b). Multi-analyst designs have been proposed in response (Aczel et al. 2021), and large-scale evidence generation applies one pre-specified design to a set of questions and reports all estimates (Schuemie et al. 2018; Schuemie et al. 2020). In perinatal pharmacoepidemiology, time-related biases, chiefly immortal time bias, affected more than half of the studies in a recent systematic review (Ukah et al. 2022); these biases, like confounding by indication and the selection bias introduced by restricting cohorts to live births (Huybrechts et al. 2019), are reduced only by changing the design and re-running every analysis.

Large language models write analysis code quickly (Huang et al. 2024), but their accuracy on 293 biomedical coding tasks was below 40%, rising to 74% when an analysis plan was refined before any code (Wang et al. 2026); the best AI agent on a benchmark of observational studies in a clinical database completed 39.9% of tasks (Li et al. 2026); and an AI agent analysing a clinical dataset made execution errors that recurred identically across independent repetitions (Wu et al. 2026). Furthermore, generated code is less reliable in Stata than in Python or R (Winberg et al. 2026), and as design consultants these models agree with experts on half of ATC codes and a fifth of ICD codes (Ompad et al. 2026). In a randomised comparison of teams reproducing published analyses, however, teams directing an AI tool reproduced 91% of results and human-only teams 94%, against 37% for teams led by AI (Brodeur et al. 2026). Use on protected health data raises further questions of confidentiality and accountability (Ong et al. 2024).

Investigators can thus keep the clinical question, the analysis plan and the design, leave implementation to an AI agent, and establish correctness by a test that does not depend on how the code was produced. Independent programming of the same specification, with comparison of the output, is an established method of validating statistical programs, adopted in the risk-based approach of the UK registered clinical trials units (Gamble et al. 2024), and in a primary-care database two analytic tools implementing one protocol reached exact concordance once every operational choice had been specified (Seesaghur et al. 2021). Within the ADVANCE project we describe a workflow built on this division of labour, with implementation of every analysis in Python and Stata as the acceptance test, which on a national primary-care cohort of pregnancies in Italy allowed the whole research space defined by the extraction protocol to be covered, a common design to be revised in successive versions and every implementation to be verified.

## 2 Methods

### 2.1 Data source

The data come from THIN Italy (Cegedim Health Data), a longitudinal database of anonymised electronic records contributed by Italian general practitioners, with more than 900,000 active patients and about 550 contributing practitioners. Diagnoses are recorded in the International Classification of Diseases, Ninth Revision, Clinical Modification (ICD-9-CM), mapped where possible to the Tenth Revision (ICD-10), and prescriptions carry the national product code with its Anatomical Therapeutic Chemical (ATC) classification. The validity of THIN data for pharmacoepidemiology and their use for studying medicines in pregnancy have been documented in the United Kingdom (Lewis et al. 2007; Cea-Soriano et al. 2013), and the choice and use of the database followed published guidance (Hall et al. 2012). The prevalence of major chronic conditions in THIN Italy is comparable with that in another Italian general-practice database and in the national health survey (Table S1).

The licensed extract, received in April 2025, included 22,152 women aged 15–44 years at extraction with at least one pregnancy-related record, their diagnoses, laboratory results and prescriptions, restricted to 19 ATC classes specified in the data request before any analysis (A01*, A10*, B01*, C02*, C03*, C07*, C08*, C09*, C10*, G02*, H03*, J05*, J07*, L04*, M01*, N03*, N05*, N06*, R03*). Direct and geographical identifiers were removed at source. All analyses were run on a local workstation holding the extract.

### 2.2 Research programme and analytic workflow

The work was part of ADVANCE (ADVerse reactions to drugs and vaccines, perinatal heAlth and womeN’s soCial wEllbeing), a research project on the safety of medicines and vaccines in pregnancy and on perinatal health, whose programme on this database comprised every question on medicine use and safety in pregnancy that the extraction perimeter could support, for example non-steroidal anti-inflammatory drugs (NSAIDs) and anticoagulants in early pregnancy, antidepressants and vaccination. In each research line (Figure 1) investigators formulated the clinical question, framed it against the literature through structured searches of Consensus (Consensus, n.d.) and scite (Nicholson et al. 2021) and reading of the full texts, recorded the expected result and wrote an analysis plan within the common design. An AI coding agent (Claude Code, Anthropic; Claude Sonnet 4.6 and Claude Opus 4.8 during the study period) translated the plan into code and revised it in a continuing exchange with the investigators, who took every design decision. The code was executed locally, and programs wrote every reported quantity to output files, so no number was transcribed by hand. Each line was implemented separately in Python and in Stata, the Stata code being written in a separate session from the specification alone and without access to the Python code, and results were accepted only when the two agreed. Investigators and the AI agent read the aggregated tables together against the expected result and the literature, and discordance prompted a check of data and code.

**Figure 1.**
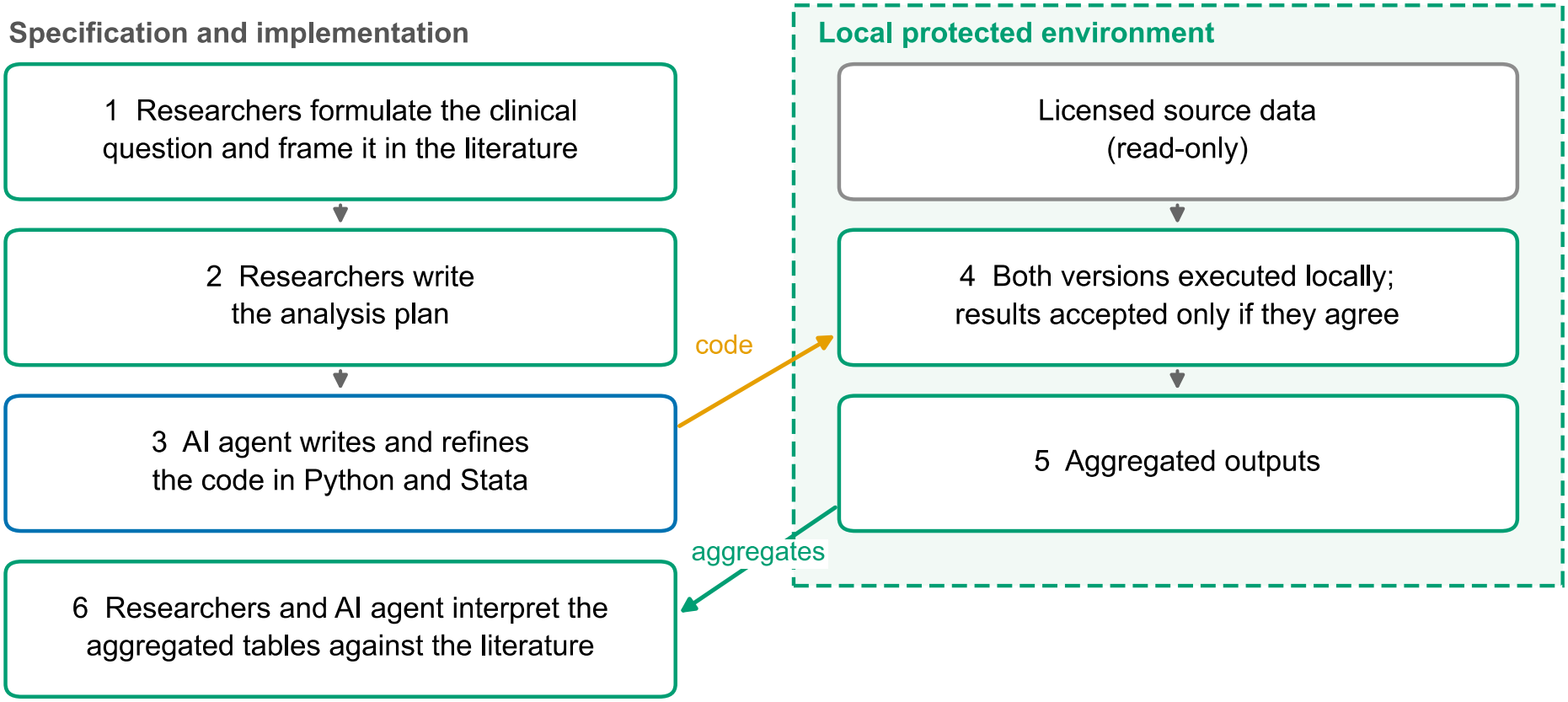
Analytic workflow. Investigators formulate the clinical question, frame it against the literature and write the analysis plan; the AI coding agent writes and refines the code, which is executed locally on the licensed extract; results leave the local environment only as aggregated tables, which investigators and the AI agent read against the literature.

When a defect or a better method was identified in one line, the correction was made in the common design and every line was re-run. The design was also audited against 100 methodological papers on pharmacoepidemiology in pregnancy and on routinely collected data: a multi-agent AI workflow extracted and consolidated the pitfalls, and for each one an AI agent acting as adversarial reviewer tried to demonstrate that the design was affected before accepting that it was avoided or mitigated; the investigators reviewed every verdict. All analyses can be re-executed from the source extract and the archived code, in either language, without any AI system.

### 2.3 Cohort construction

The unit of analysis was the pregnancy episode, identified from ICD-10 and ICD-9-CM pregnancy codes, including raw ICD-9-CM codes without an ICD-10 mapping (Table S2). Records of the same woman more than 300 days apart were assigned to different episodes, with index dates from 2013 to 2023. The index date was the first antenatal record when no outcome was recorded; otherwise it was the earlier of the first antenatal record and the outcome date minus a duration fixed by outcome type (280 days for term birth, 245 for preterm birth and 70 for pregnancy loss), within a maximum gestation of 300 days for births and 168 for losses, consistent with published pregnancy algorithms (Matcho et al. 2018). The primary outcome, adverse pregnancy outcome, was a composite of spontaneous abortion, unspecified pregnancy loss and preterm birth, anchored to the episode. The reference category comprised documented births other than preterm births and episodes without a recorded outcome whose follow-up, to the earlier of the end of observation and the last recorded contact, reached 280 days, assumed to end at term. Episodes with shorter follow-up and elective terminations were excluded. The cohort was not restricted to live births, which avoids the selection bias that such restriction introduces when the outcome competes with pregnancy loss.

### 2.4 Common analytic design

In the design shared by all research lines (Table 1), exposure was defined as at least one prescription in the first 70 days from the index date, a window common to all pregnancies that removes the immortal time bias created when exposure is assessed over pregnancies of different length (Ukah et al. 2022; Daniel et al. 2015); classification of exposure by trimester is robust to the error in gestational dating typical of administrative data (Zhu et al. 2020) (Figure S1). The primary model was logistic regression with standard errors clustered by woman, adjusted for maternal age, calendar period, class-specific confounders and the Charlson comorbidity index measured before the index date; indications for the drug were ascertained over the whole record, to limit confounding by indication, and background conditions only before the index date. Sensitivity analyses common to all lines addressed outcome and exposure misclassification, protopathic bias, confounding by indication and unmeasured confounding (Table 1). Diagnostic secondary outcomes were treated as exploratory because of detection bias. The design follows current guidance for drug safety studies in pregnancy using healthcare data (Huybrechts et al. 2019).

**Table 1.** Analytic design common to all research lines, and the bias each element addresses.

| **Element** | **Specification** | **Bias or problem addressed** |
|---|---|---|
| Unit of analysis | Pregnancy episode; records >300 days apart start a new episode | Merging of repeated pregnancies |
| Index date | Earlier of first antenatal record and outcome date minus 280, 245 or 70 days by outcome type, within a maximum gestation; first antenatal record when no outcome is recorded | Index falling on the outcome itself |
| Exposure dating | Clinical contact date of the prescription | Dating by database load timestamp |
| Primary exposure | ≥1 prescription on days 0–70 from index | Immortal time bias from windows of different length |
| Primary outcome | Spontaneous abortion, unspecified loss or preterm birth, against documented and assumed term births; no restriction to live births | Selection bias from live-birth restriction |
| Primary model | Logistic regression, cluster-robust errors by woman; age, calendar period, class-specific confounders, pre-index Charlson index | Non-independence of repeated pregnancies; comor-bidity burden |
| Confounder timing | Indication ascertained over the whole record; back-ground conditions before index | Confounding by indication recorded late; adjustment for post-index events |
| Sensitivity analyses | Documented outcomes only; time-dependent Cox; exclusion of prescriptions 7 or 14 days before a dated outcome; active comparator; ≥2 prescriptions; look-back ≥365 days; E-value | Outcome misclassification; protopathic bias; con-founding by indication; exposure misclassification; unmeasured confounding |
| Secondary outcomes | Diagnostic outcomes reported as exploratory | Detection bias |
| Calendar-period analyses | Share of all prescriptions; outcomes restricted to fol-low-up ≥330 days | Secular change in recording completeness; truncated follow-up |

### 2.5 Reporting

The study follows the Guidelines for Good Pharmacoepidemiology Practices (“Guidelines for Good Pharmacoepidemiology Practice (GPP)” 2016) and is reported according to RECORD-PE (Langan et al. 2018). Counts are reported as aggregated output; no individual-level data were retained after the end of the project.

## 3 Results

### 3.1 Study cohort

Of 19,332 pregnancy episodes identified in 16,674 women, 5,367 (27.8%) lacked sufficient follow-up and 156 were elective terminations, leaving 13,809 analysable episodes in 11,998 women (Figure 2). The outcome was documented in 2,802 episodes and assumed to be a term birth in 11,007. The adverse pregnancy outcome occurred in 1,678 episodes (12.2%): 1,547 spontaneous abortions, 99 unspecified losses and 32 preterm births. Maternal age at index was 35 years or more in 40.5% of episodes, and 66.4% of episodes began before March 2020. The most frequent conditions recorded before the index date were asthma (3.1%), hypertension (1.5%), diabetes (1.4%) and depression (1.1%) (Table 2; Figure S2).

**Table 2.** Characteristics of the analysable cohort (13,809 pregnancy episodes in 11,998 women).

| **Characteristic** | **n** | **%** | **Characteristic** | **n** | **%** |
|---|---|---|---|---|---|
| **Maternal age at index, years** |  |  | **Pregnancy outcome** |  |  |
| <18 | 98 | 0.7 | Assumed term birth (no outcome, follow-up ≥280 days) | 11,007 | 79.7 |
| 18–24 | 1,132 | 8.2 | Documented birth | 1,124 | 8.1 |
| 25–29 | 2,599 | 18.8 | Spontaneous abortion | 1,547 | 11.2 |
| 30–34 | 4,386 | 31.8 | Pregnancy loss, unspecified | 99 | 0.7 |
| 35–39 | 3,835 | 27.8 | Preterm birth | 32 | 0.2 |
| ≥40 | 1,759 | 12.7 | Adverse pregnancy outcome (composite) | 1,678 | 12.2 |
| **Index date** |  |  | **Conditions recorded before the index date** |  |  |
| Before March 2020 | 9,171 | 66.4 | Asthma | 431 | 3.1 |
| March 2020 to December 2021 | 3,145 | 22.8 | Hypertension | 206 | 1.5 |
| 2022 onwards | 1,493 | 10.8 | Diabetes | 190 | 1.4 |
|  |  |  | Depression | 152 | 1.1 |
|  |  |  | Epilepsy | 70 | 0.5 |
|  |  |  | Rheumatic disease | 34 | 0.2 |
|  |  |  | Charlson comorbidity index >0 | 997 | 7.2 |

**Figure 2.**
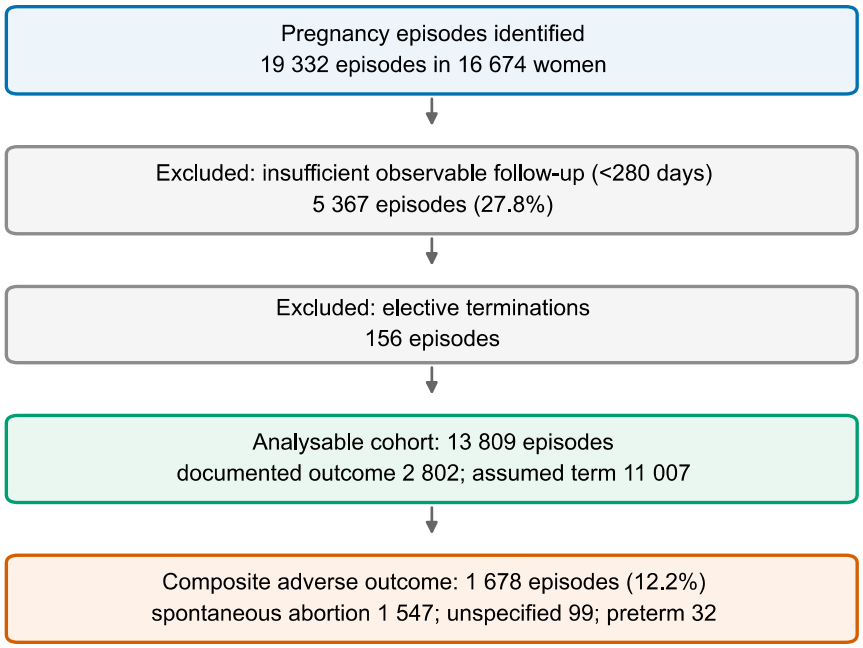
Attrition from identified pregnancy episodes to the analysable cohort. Episodes with insufficient follow-up are mostly recent pregnancies, and elective terminations were outside the analytic scope. Documented outcomes comprise 1124 births, 1547 spontaneous abortions, 99 unspecified losses and 32 preterm births.

### 3.2 Evolution of the analytic design

The design was developed over five successive versions, each correcting the defects found in the previous one, until the methodological audit and the sensitivity analyses designed to stress the design found no further defect (Figure 3); eleven defects were corrected. The first version identified pregnancies only from complication codes and excluded pregnancies followed through routine antenatal care, a selection bias: it retained 4,294 analysable women, 26.9% of whom had a recorded spontaneous abortion. Adding antenatal-care codes raised the analysable population to 10,833 women, and parsing ICD-9-CM codes that the export had left without an ICD-10 mapping recovered a further 1,295 analysable women (12,128 in all). An audit of data construction then found that prescriptions had been dated by the database load timestamp and that the index date often coincided with the outcome; the fourth version rebuilt exposure on the clinical contact date, back-calculated the index from the outcome and moved from women to pregnancy episodes, giving the final cohort of 13,809 episodes, 11.2% with a recorded spontaneous abortion. The fifth version fixed the design and inference choices in Table 1. The audit consolidated 22 pitfalls; two were judged avoided, ten mitigated and ten partially addressed, and none was left unaddressed. It led to four sensitivity analyses being added to every line with a risk model (peri-outcome exclusion, active comparator, two-prescription definition, E-value).

**Figure 3.**
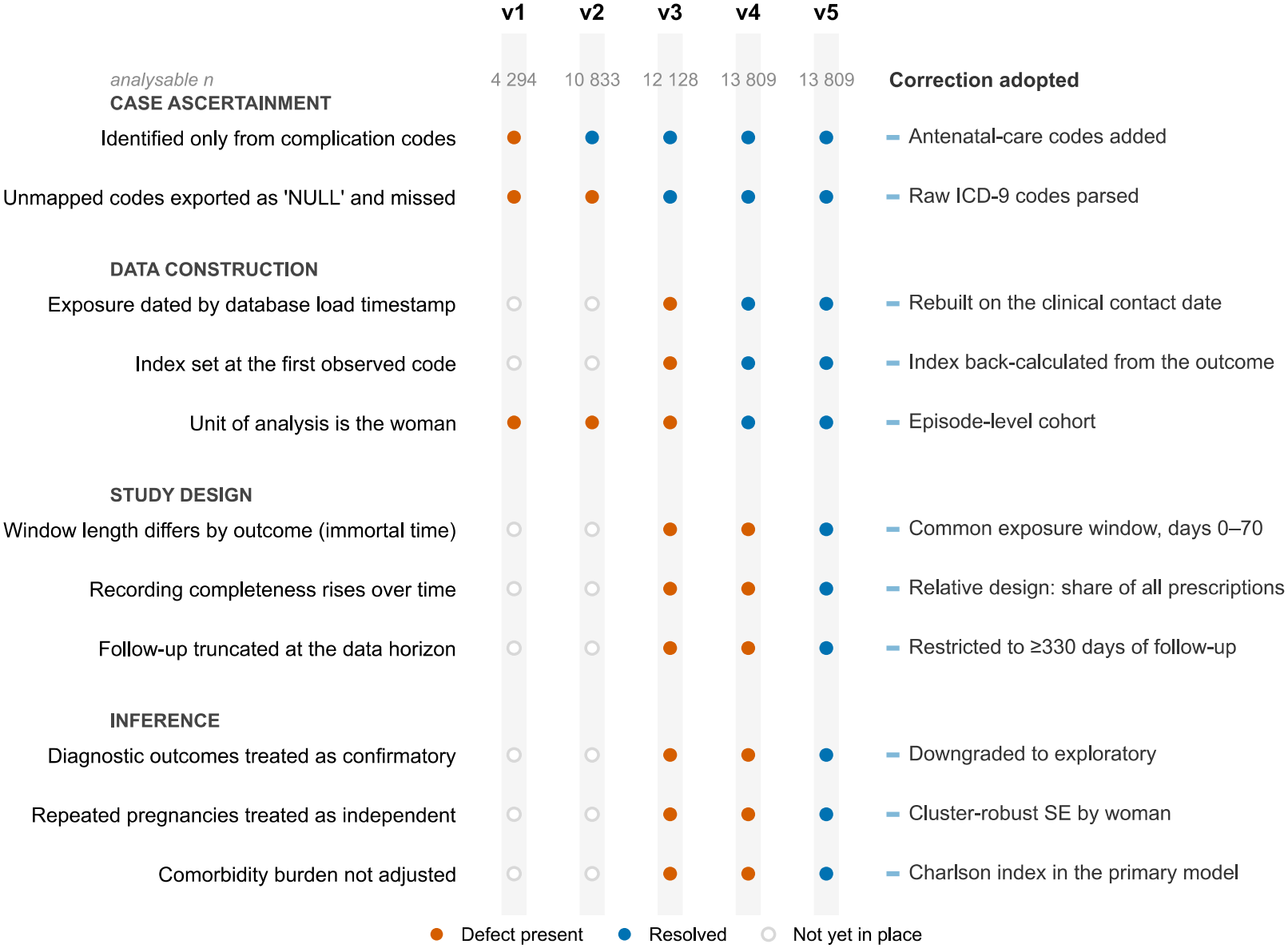
Successive versions of the analytic design and the defect corrected at each step. Analysable n refers to women in v1–v3 and to pregnancy episodes in v4–v5. SE, standard error.

### 3.3 Coverage of the research space

Fourteen research lines were executed, each producing the same set of outputs, eleven on twelve ATC classes or groups of classes (NSAIDs and anticoagulants shared one line) and three on cross-cutting themes (overall drug utilisation, switching patterns and the COVID-19 period) (Figure 4). The number of episodes with at least one prescription during pregnancy ranged from 22 for immunosuppressants to 1,587 for anticoagulants, and 5,720 episodes (41.4%) had at least one prescription in any extracted class. Three questions were downgraded because the data did not support the analysis planned (Table S3): polyendocrine metabolic ovarian syndrome (PMOS, the new name of polycystic ovary syndrome [Teede et al. 2026]) was recorded far less often than expected, glucagon-like peptide-1 receptor agonists were almost absent during pregnancy, and severe asthma could not be identified.

**Figure 4.**
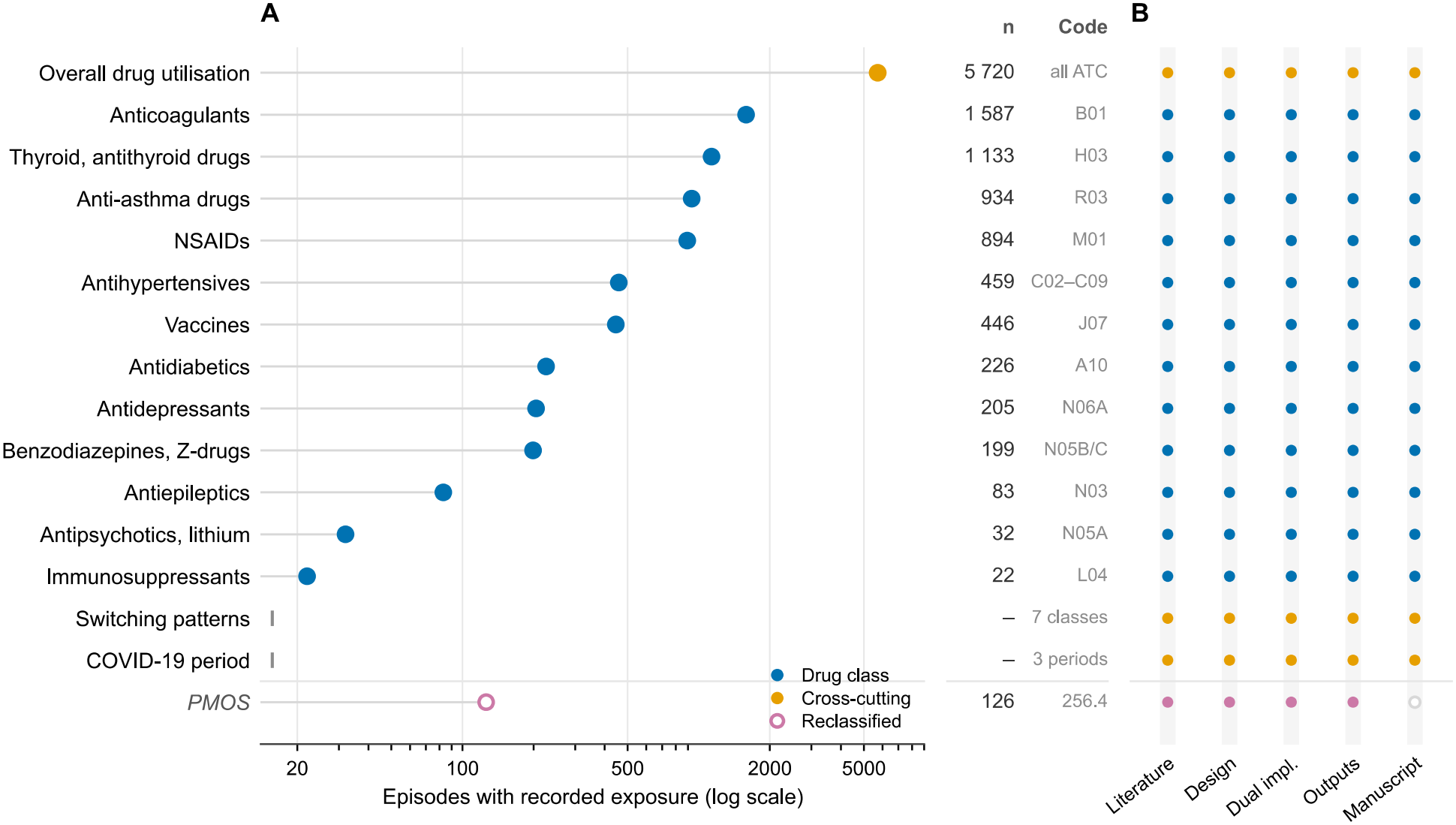
Research lines executed within the pre-defined extraction perimeter (A) and uniformity of the workflow applied to each (B). Panel A: pregnancy episodes with at least one prescription during pregnancy, logarithmic scale, non-exclusive across lines; switching patterns and the COVID-19 period have no single exposure denominator (grey tick); for polyendocrine metabolic ovarian syndrome (PMOS), coded as polycystic ovary syndrome in the study period, the count refers to diagnoses recorded before the index date. Columns n and Code give the count and the ATC code, or the ICD-9-CM code for PMOS. Panel B: literature framing, common design, dual implementation checked for parity, complete output set, planned manuscript; the open circle marks the step not pursued after reclassification. ATC, Anatomical Therapeutic Chemical; ICD-9-CM, International Classification of Diseases, Ninth Revision, Clinical Modification; NSAIDs, non-steroidal anti-inflammatory drugs.

### 3.4 Verification

During development the discordances between the two implementations were traced to defects in the code, such as many-to-many joins between women and episodes handled as one-to-one, deduplication before date filtering and language-specific limits on lists of strings, all corrected before the final analyses. Discordances disappeared as the specification became explicit, and in the final analyses the two implementations agreed on all fourteen lines, with differences confined to rounding in distant decimal places.

## 4 Discussion

With an AI coding agent confined to implementation verified by dual-language parity, we examined every question that the extraction protocol could support and revised a common design in five successive versions, keeping fourteen lines comparable. The largest correction concerned case ascertainment, where identifying pregnancies from complication codes alone introduced a selection bias and retained a population in which 26.9% of women had a recorded spontaneous abortion, against 11.2% of episodes once antenatal-care records were included, as they are in pregnancy algorithms built for other primary-care and multinational data sources (Minassian et al. 2019; Limoncella et al. 2026). An error of this size is not visible within a single analysis; conversely, it surfaced here because several questions shared one cohort read against external expectation.

The final frequency is close to the 12.8% of recognised pregnancies ending in miscarriage in a Norwegian national register (Magnus et al. 2019) and the 13.8% in a UK primary-care register linked to hospital records (Riley et al. 2022), and below the pooled 15.3% across countries (Quenby et al. 2021). However, general practitioners record a pregnancy loss more often than a birth, which takes place in hospital, so adverse outcomes are over-represented among documented outcomes (1,678 of 2,802); counting episodes followed for 280 days without a recorded outcome as term births restores the denominator at the price of classifying unrecorded losses as births, and the sensitivity analysis restricted to documented outcomes measures how much this choice weighs. Absolute frequencies therefore describe clinically recognised losses that reach primary care, and associations should be read on the contrast between exposed and unexposed episodes within the database.

Like large-scale evidence generation (Schuemie et al. 2018; Schuemie et al. 2020) and signal-detection studies in pregnancy (Hwang et al. 2024; Bowen et al. 2026), our narrower programme counters selective analysis and reporting: the workflow requires each line to begin from a clinical question with a recorded expected result, endpoint and model were fixed, the sensitivity analyses called for by the vibration-of-effects literature (Patel et al. 2015; Klau et al. 2021; Palpacuer et al. 2019) were run on every line with a risk model, and the full denominator is reported, including the three questions that the data could not support.

Each step required a continuing exchange between investigators and the AI agent, with direction and critical choices left to the investigators. Statistical packages differ in defaults that can change inference (Wang 2026), and parity obliges the investigators to state each such choice in the specification (Seesaghur et al. 2021). Parity, nevertheless, leaves the specification itself untested, so a misreading shared by both implementations, of the kind that recurs across repetitions of the same AI agent (Wu et al. 2026), would pass; only the design audit and the comparison with the expected result can expose it. On licensed data the code describes a study more completely than any text, since a written description admits divergent implementations (Ostropolets et al. 2023), yet of 31 published methods for identifying pregnancies in routinely collected data three provided reusable code (Mazzone et al. 2026).

Revision stopped when the audit found no unaddressed pitfall, the two implementations agreed, and each result was consistent with the expected result or its divergence had been explained. The immortal time bias that arises from exposure windows of different length was removed by construction, selection bias in case ascertainment was reduced, while confounding by indication and detection bias may persist; they are declared in each line, with the E-value for unmeasured confounding.

The approach covered every answerable question under one design, corrected each bias once for all lines, shortened the time from analysis plan to verified result, accepted code on a test independent of how it was produced, and left numbers that were never transcribed by hand and public code that runs without AI. As the licence required, individual-level data were destroyed, so re-execution requires an identical extract, and the research space was bounded by the classes requested in advance. Primary-care records capture pregnancy loss and preterm birth incompletely and do not record hospital care (Cea-Soriano et al. 2013; Minassian et al. 2019); in Italy antenatal care is provided mostly by gynaecologists and obstetric services outside general practice, so specialist prescriptions and diagnoses reach the general practitioner’s record only in part, which is why, for example, severe asthma could not be identified. In addition, the composite outcome joins events of different clinical weight, a preterm birth with a live child and a pregnancy loss, but with 32 preterm births among 1,678 events it is in practice an outcome of early pregnancy loss.

Only the code is bound to the variables and files of THIN Italy; the design rules (an extraction perimeter declared in advance, an episode-level cohort with an anchored index date, a common early-pregnancy exposure window, dual implementation with parity and uniform outputs) do not depend on the source. Other databases recording pregnancy outcomes and dated prescriptions, such as the linked regional prescription, hospital and birth-certificate databases used to monitor medication use in pregnancy in Italy (Belleudi et al. 2021) or congenital anomaly registries, would need their variables mapped to the existing code, a task the AI agent can perform under the same parity check. Investigators planning studies on licensed data should therefore request an extraction wide enough for the questions that will become answerable and report failed feasibility assessments as results.

## 5 Conclusions

When the clinical question stays with the investigators and the AI agent works on implementation, the computing capacity of the agent serves to expose distortions in the data and to correct them across all questions at once, and clinicians receive a result with its stated limits where a conventional programme would often conclude that the question cannot be studied. What can be learnt then depends on the quantity and quality of the data, and the approach applies beyond pregnancy to any programme of questions on licensed routinely collected data. Editors, reviewers and regulators assessing an AI-assisted analysis should ask who specified the design, how the implementation was verified and whether the analysis runs without AI, and authors should report these three elements.

## Supporting information

RECORD-PE checklist

## Data Availability

The data were obtained under licence from a commercial primary-care database provider (THIN Italy, Cegedim Health Data) and are not publicly available; access requires a licence agreement with the provider. Under the terms of that agreement all individual-level data, original and derived, were destroyed at the end of the project. The analysis code in Python and Stata, which includes the code lists used to identify pregnancies, outcomes and exposures, is deposited on Zenodo (doi:10.5281/zenodo.23484258).

https://doi.org/10.5281/zenodo.23484258

## Declarations

### Ethics Statement

This study is a retrospective analysis of de-identified, routinely collected primary-care data obtained under a data licence agreement. The extract contains no direct or geographical identifiers, and individual patients could not be identified by the investigators. In accordance with applicable legislation on the secondary use of anonymised health data, no ethics committee approval was required. Individual-level data were destroyed at the end of the project, and only aggregated results and analysis code were retained.

### Patient Consent Statement

Individual informed consent was not required for this secondary analysis of anonymised routinely collected data

### Data Availability Statement

The data were obtained under licence from a commercial primary-care database provider and are not publicly available; access requires a licence agreement with the provider. Under the terms of that agreement all individual-level data, original and derived, were destroyed at the end of the project. The analysis code in Python and Stata, which includes the code lists used to identify pregnancies, outcomes and exposures, is deposited on Zenodo (doi:10.5281/zenodo.23484258). Powered by CEGEDIM HEALTH DATA, a Cegedim Group Company.

### Use of Artificial Intelligence

An AI coding agent (Claude Code, Anthropic) was used to draft and revise analysis code to the investigators’ specification, to search the literature during question framing and to read the aggregated outputs together with the investigators. A multi-agent workflow of the same agent (Claude Opus 4.8) conducted the methodological audit, extracting design pitfalls from 100 papers and testing the design against each of them as an adversarial reviewer; the investigators reviewed every verdict. Correctness of the code was assessed by separate implementation in a second statistical language and comparison of results. All analyses can be re-executed from the source data and the archived code without any AI system. Claude (Anthropic) was also used to assist with English language editing and stylistic refinement of the manuscript. The study design, the analyses, the argumentation and the conclusions are the authors’ own; the authors reviewed and edited the text and take full responsibility for its content

