## Supplementary Material (Tables S1-S3, Figures S1-S2) for "Artificial intelligence-assisted pharmacoepidemiology in pregnancy: a privacy-preserving workflow for bias control in a national primary-care database"

**Table S1. Prevalence of chronic conditions in the THIN Italy population and in national reference sources.**

| Condition | THIN Italy, % | Health Search 2021, % | ISTAT 2024, % |
| --- | ---: | ---: | ---: |
| Hypertension | 22.5 | 29.2 | 19.1 |
| Type 2 diabetes | 8.6 | 7.9 | 6.3 |
| Depression | 5.8 | 5.0 | – |
| COPD | 2.3 | 2.7 | – |
| Atrial fibrillation | 2.8 | 3.2 | – |
| Stroke or myocardial infarction | 1.2 | – | – |

THIN Italy: Cegedim Health Data, data on file (2024). Health Search 2021: lifetime prevalence among the patients of the general practitioners in the Health Search network of the Italian College of General Practitioners and Primary Care (SIMG), XVI Health Search Report, 2023. ISTAT 2024: chronic conditions reported by the resident population of all ages in the national survey Aspetti della vita quotidiana (dataset Stato di salute, esploradati.istat.it); diabetes of any type. Dashes mark conditions without a comparable estimate: the ISTAT survey does not record COPD, depression or atrial fibrillation, and Health Search reports ischaemic stroke (4.5%) and ischaemic heart disease (4.1%) separately. COPD, chronic obstructive pulmonary disease.

**Table S2. Diagnostic codes used to identify pregnancy episodes and to classify their outcomes.**

| Use | ICD-10 | ICD-9-CM (records without an ICD-10 mapping) |
| --- | --- | --- |
| Pregnancy-related record | Chapter O (O00–O99); Z34, Z36 | 630–679; V22–V24, V27, V28 |
| Spontaneous abortion and other early loss | O00–O03 | 632, 634 |
| Pregnancy loss, unspecified | – | 637, 638 |
| Preterm birth | O60 | – |
| Birth | O80–O84; Z37 | 650; V27 |
| Elective termination (excluded) | O04 | 635, 636 |

When an episode carried more than one outcome code, the outcome was assigned in the order preterm birth, birth, spontaneous abortion, unspecified loss, elective termination. ICD-9-CM codes were read from the raw diagnostic field when the export carried no ICD-10 mapping. ICD-10, International Classification of Diseases, Tenth Revision; ICD-9-CM, Ninth Revision, Clinical Modification.

**Table S3. Research questions downgraded because the data did not support the analysis planned.**

| Question planned | Finding in the extract | Decision |
| --- | --- | --- |
| Medicine use and outcomes in polyendocrine metabolic ovarian syndrome (PMOS), coded as polycystic ovary syndrome (ICD-9-CM 256.4) | Recorded before the index date in 126 episodes (0.9%), against an expected prevalence of one woman in eight (Teede et al. 2026) | Analysed as a stratum of the antidiabetic line |
| Safety of glucagon-like peptide-1 receptor agonists in pregnancy | Prescribed in 3 episodes during pregnancy and 26 after birth | Discontinuation around conception described; no risk analysis |
| Treatment step and outcomes in severe asthma | Biological treatments in 1 episode; emergency and hospital care not recorded in the database | Severe step not analysed |

Four extracted classes did not give rise to a research question: lipid-modifying agents (C10, 48 episodes exposed during pregnancy) and antivirals (J05, 29) were too rarely prescribed; other gynaecologicals (G02) were prescribed in relation to the outcome (cabergoline and methylergometrine); stomatological preparations (A01) raised no safety question in pregnancy.

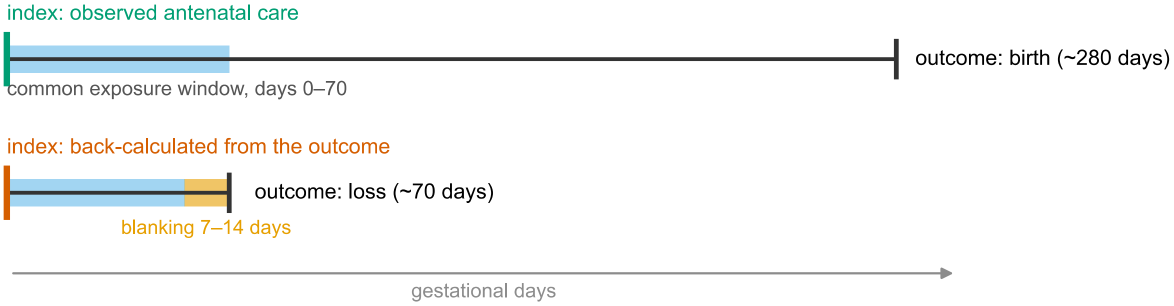


**Figure S1. Episode-level design and the common early-pregnancy exposure window.** The index date is usually the first antenatal record in pregnancies ending in birth and the back-calculated date in early losses; a window common to all pregnancies equalises the opportunity for exposure. In early losses the window covers almost the whole gestation, and an exclusion (blanking) period of 7 or 14 days before the outcome removes the peri-outcome zone.

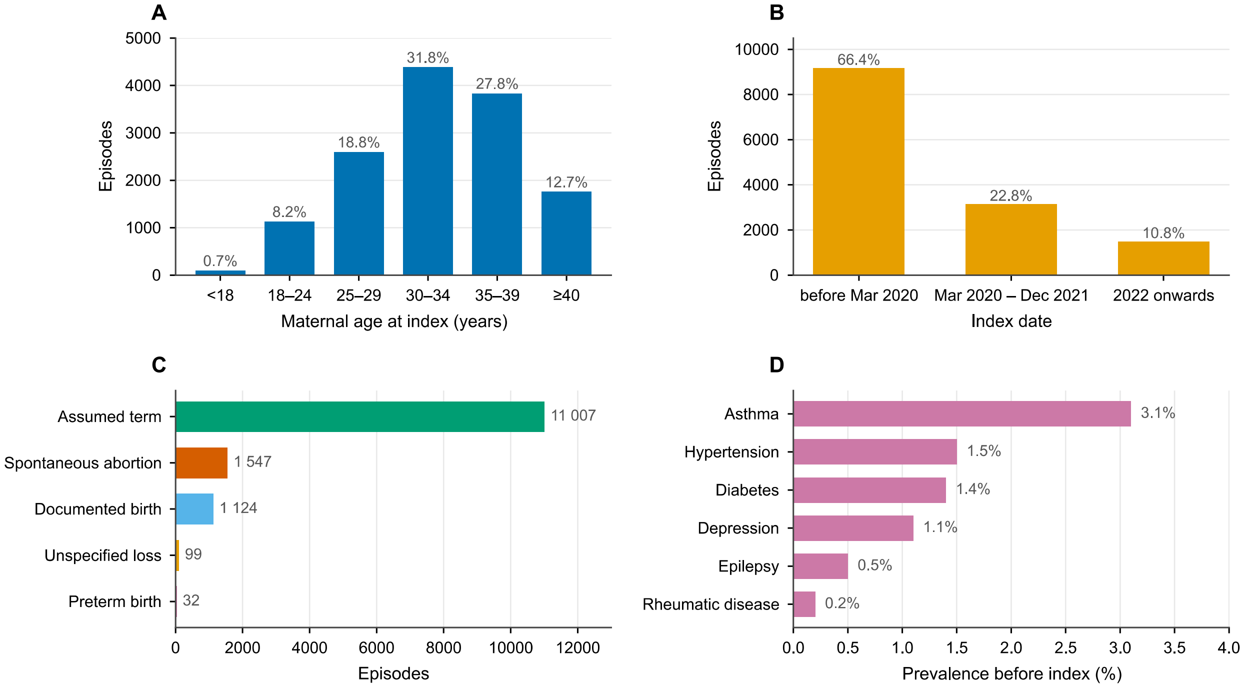


**Figure S2. Characteristics of the analysable cohort.** (A) maternal age at index; (B) index date; (C) pregnancy outcomes; (D) maternal conditions recorded before the index date.
